# Global, regional and income-group patterns in youth mortality and causes of death, 1990–2023: a GBD time-series analysis with a focus on Iran

**DOI:** 10.64898/2026.12.27.26371572

**Authors:** Khashayar Ashkbous, Mahdiyeh Heydari, Mehdi Yaseri, Maryam Tajvar

**Author notes:** Corresponding author; (MT).

## Abstract

Youth mortality has declined more slowly than childhood mortality. We examined all-cause and cause-specific mortality among people aged 15–24 years by WHO region and World Bank income group, with a comparative focus on Iran. We conducted an ecological time-series analysis of Global Burden of Disease Study 2023 estimates for 1990–2023 across 204 countries and territories. Log-linear regression with HC3 heteroskedasticity-consistent standard errors estimated annual percentage changes (APCs) and 95% confidence intervals (CIs), with Newey–West autocorrelation-consistent sensitivity analyses. Pooled interaction models compared temporal slopes across income groups and between Iran, the Eastern Mediterranean Region (EMR) and the global benchmark. Global youth mortality declined from 193.55 to 117.51 per 100 000 (39.28%; APC −1.82%, 95% CI −2.04% to −1.61%). Declines were fastest in South-East Asia (APC −3.27%) and the Western Pacific (−2.91%), and slowest in the Americas (−0.44%) and EMR (−0.59%). Substance use disorder mortality increased in the Americas (APC +5.75%), and HIV/AIDS and sexually transmitted infection mortality increased in the Western Pacific (+6.48%). Transport injury mortality declined faster in high-income than low-income countries (APCs −3.42% and −0.57%). In Iran, mortality declined by 59.98% (APC −1.88%); the estimated slope differed from EMR (interaction p<0.0001), but not from the global benchmark (p=0.808). Injury-related mortality in Iran declined by 67.28%. Youth mortality declined globally, but progress varied by region, income group and cause. The findings highlight the need for equity-oriented transport safety, substance use prevention and youth-responsive health services.

## Introduction

Adolescence and youth (aged 15–24 years, contextualized as 10–24 years within broader United Nations frameworks) represent a pivotal phase of physiological maturation, neurodevelopmental plasticity, and psychosocial transition [1, 2]. Comprising approximately 1.2 billion individuals globally—over 16% of the world’s population—youth constitute the demographic backbone of global human capital, workforce productivity, and societal innovation [3, 4]. Targeted investment in youth confers a well-established “triple dividend”: securing immediate well-being, averting adult non-communicable risk factors, and safeguarding future generations [5, 6].

Despite this imperative, longitudinal evidence reveals that youth survival has lagged substantially behind gains in early childhood, generating an enduring “missing middle” in global health policy [3, 7]. Between 1990 and 2019, under-5 mortality fell by 59% worldwide, whereas mortality among youth aged 15–24 years declined by only 34% [3, 8]. The annual pace of reduction among older adolescents aged 15–19 years (1.3% in males and 1.6% in females) was nearly half that observed in children aged 1–4 years (2.4% and 2.5%, respectively) [3], inverting historical benchmarks: by the early 2000s, all-cause mortality rates in young men aged 15–24 years were two to three times higher than in boys aged 1–4 years [7]. Recent Global Burden of Disease (GBD) estimates indicate that over 2.1 million individuals aged 5–24 years die annually—accounting for 31% of all deaths under 25 years in 2024, up from 21% in 1990 [4]—with global mortality declines in youth decelerating since 2015 and reversing in certain low-mortality settings, underscoring the urgency of Sustainable Development Goal 3.4 (SDG 3.4) [4, 9, 10].

This lagging progress reflects a distinctive etiological profile dominated by external, behavioral, and structural determinants rather than conventional childhood infectious diseases [5, 11]. Globally, among young people aged 10–24 years (based on GBD benchmarks), communicable, maternal, neonatal, and nutritional (CMNN) conditions contributed 32.1% of all deaths, non-communicable diseases (NCDs) represented 27.0%, and overall injuries accounted for 40.9%—comprising 32.7% from transport, unintentional, and interpersonal injuries (excluding self-harm) and an additional 8.2% from self-harm [3, 12, 13]. Road traffic injuries represent the leading single cause of death among youth aged 15–24 years globally (14% of male deaths vs. 5% of female deaths) [14, 15]. Pronounced sex disparities persist across almost all regions, with males accounting for 61% of all youth fatalities and experiencing slower declines than females [3, 4, 16]. Conversely, young females continue to shoulder severe reproductive health vulnerabilities, with maternal conditions representing the leading cause of death among females aged 20–24 years (17.1%) and the fourth leading cause among those aged 15–19 years (11.5%) [5].

Simultaneously, the epidemiological transition has catalyzed complex psychiatric and behavioral challenges [1]. Years of life lost (YLLs) attributable to mental disorders have escalated in young populations despite overall declines in organic NCDs [17, 18]. Suicide remains a foremost cause of premature death, exhibiting rising trajectories in several Latin American and European regions [13, 19, 20], compounded by escalating substance use disorders—particularly alcohol misuse and synthetic opioids—which have emerged as predominant behavioral risk factors for youth fatal injuries, violence, and overdose in high-income economies [21–25].

Macroeconomic gradients and structural inequities heavily dictate youth survival [26, 27]. Over 97% of global adolescent and youth deaths occur in low- and middle-income countries (LMICs) [5], with sub-Saharan Africa now accounting for nearly half of all global deaths among older children and youth despite housing less than a quarter of that population [3, 4, 8]. Furthermore, economic transition has fostered a “transport injury paradox” [14, 15]: while high-income settings achieved marked road safety gains, low-income nations experienced an 80.5% surge in absolute road traffic fatalities between 1990 and 2019 as rapid motorisation outpaced road engineering and trauma care systems [14, 15]. Widening income inequalities, youth unemployment, and limited secondary education remain powerful macroeconomic predictors of youth mortality differentials [28–31].

In the Eastern Mediterranean Region (EMR), chronic geopolitical volatility, armed conflict, and forced displacement have established collective violence and war as leading causes of youth mortality [3, 32, 33]. Compounded by high pooled road traffic injury mortality rates (31.4 per 100 000 population) [34], EMR has registered the slowest rate of youth mortality decline among WHO regions [35]. Within this regional context, the Islamic Republic of Iran presents a distinct trajectory [36]. Following the post-1980 expansion of a primary health care (PHC) network, communicable and maternal causes were curtailed early [36]. However, Iran historically recorded among the highest road traffic mortality rates globally (58 per 100 000 injury deaths and 26.9% of total YLLs in the early 2000s) [37, 38], before subsequent multi-sectoral road safety and emergency trauma (EMS-115) initiatives coincided with substantial injury reductions [38, 39]. Yet, emerging national concerns regarding substance use disorders, youth self-harm, and chronic diseases necessitate longitudinal benchmarking [36, 40–43].

Despite the proliferation of global mortality estimates, significant gaps persist. Most existing reports aggregate broad age cohorts (e.g., 10–24 or 15–29 years), obscuring the distinct vulnerabilities of youth aged 15–24 years [8, 27]. Moreover, few studies have applied inferential interaction models to test slope differences across World Bank income strata or formally benchmarked Iran’s 34-year transition against regional and global trajectories [35, 36]. To address these gaps, this study aimed to: (1) evaluate 34-year temporal trends (1990–2023) in all-cause and cause-specific youth mortality (aged 15–24 years) across WHO regions and World Bank income groups; (2) quantify annual percent changes using log-linear regression with robust standard errors; (3) test for widening or narrowing cross-national income disparities; and (4) assess whether Iran’s mortality reduction trajectory differed from regional (EMR) and global averages.

## Materials and Methods

### Study Design and Population

We conducted a longitudinal ecological time-series study evaluating global, regional, and national patterns of youth mortality over a 34-year observation period (1990–2023) [3, 44]. In accordance with ecological design principles, the units of observation and analysis were aggregated geographic and macroeconomic populations rather than individual persons [27].

The target population comprised youth aged 15–24 years, adhering to the United Nations and World Health Organization (WHO) demographic definitions [1, 2]. Because international demographic repositories routinely disaggregate data into five-year intervals, data for the composite 15–24 age cohort were generated from the two constituent age strata: older adolescents (15–19 years) and young adults (20–24 years) [3].

The geographic scope spanned 204 countries and territories with continuous annual data, stratified according to:

1. The six official WHO geographic regions: African Region (AFR), Region of the Americas (AMR), South-East Asia Region (SEAR), European Region (EUR), Eastern Mediterranean Region (EMR), and Western Pacific Region (WPR) [5].
2. The four World Bank income categories: Low-income countries (LICs), lower-middle-income countries (LMICs), upper-middle-income countries (UMICs), and high-income countries (HICs), based on gross national income (GNI) per capita classifications derived via the World Bank Atlas method [45].
3. National focus: The Islamic Republic of Iran was analyzed as a dedicated focal country and benchmarked against both regional (EMR) and global averages [36].

### Data Sources and Extraction Protocol

Data were compiled from multiple authoritative, publicly accessible global health and demographic repositories:

- **Global Burden of Disease (GBD 2023):** Primary annual estimates of total deaths, age-specific mortality rates, and cause-specific mortality were extracted from the Institute for Health Metrics and Evaluation (IHME) GBD Results Tool [9, 44]. The GBD framework integrates vital registration, verbal autopsy, census, and survey data, adjusting for incomplete registration and misclassification using standardized Bayesian geospatial regression models and the Cause of Death Ensemble model (CODEm) [44]. To ensure standardized population-weighted regional and socioeconomic estimates, we extracted the pre-aggregated official GBD 2023 series for the six WHO regions and four World Bank income groups directly from the GBD Results Tool, rather than computing unweighted averages of country-level rates; within GBD, regional and income-tier rates are calculated by aggregating cause-specific deaths and population denominators across constituent countries and territories for each calendar year (see **S2 File** for extraction parameters).
- **United Nations Population Division (UN WPP):** Denominator population counts for age brackets 15–19 and 20–24 years by sex and calendar year were retrieved from the 2022 Revision of the World Population Prospects to validate population-weighted metrics [46].
- **World Bank Open Data:** Standard World Bank analytical income-group definitions based on GNI per capita (Atlas method) were referenced to contextualize the four GBD income tiers [45].
- **National Data for Iran:** Iranian national mortality metrics were cross-validated against validated epidemiological reports from the Iranian Ministry of Health and Medical Education (MOHME) death registration system and national population censuses conducted by the Statistical Center of Iran [36, 47].

Data Access Dates: All secondary datasets analyzed in this study—including GBD 2023 mortality estimates, World Bank income-group classifications, UN WPP 2022 population denominators, and Iranian national reference reports—were accessed for research purposes between 01/07/2026 and 02/07/2026 (specifically, global and regional GBD 2023 series on 01/07/2026, and World Bank income-group, UN WPP, and Iran-specific comparative datasets on 02/07/2026).

### Classification of Causes of Death

Causes of death were mapped according to the International Statistical Classification of Diseases and Related Health Problems, Tenth Revision (ICD-10) and harmonized into the four-level hierarchical structure established by GBD [44, 48]:

- Level 1 (Broad Cause Groups): (1) Communicable, maternal, neonatal, and nutritional (CMNN) diseases; (2) Non-communicable diseases (NCDs); and (3) Injuries and external causes.
- Levels 2 and 3 (Specific Etiologies): Under CMNN: Enteric infections (diarrheal diseases), respiratory infections and tuberculosis, maternal and neonatal disorders, HIV/AIDS and sexually transmitted infections (STIs), neglected tropical diseases and malaria, and nutritional deficiencies. Under NCDs: Cardiovascular diseases, neoplasms (cancers), digestive diseases, diabetes and kidney diseases, chronic respiratory diseases, substance use disorders (alcohol and drug use disorders), mental disorders, neurological disorders, musculoskeletal disorders, and skin/subcutaneous diseases. Under Injuries: Transport injuries (a GBD Level 2 category encompassing road injuries as well as other transport modalities), unintentional injuries (drowning, falls, poisonings), and self-harm and interpersonal violence (a composite GBD Level 2 category encompassing self-harm, interpersonal violence, and collective violence/legal intervention).

### Outcome Variables and Data Pre-processing

The primary outcome was the age-specific youth mortality rate (MR) expressed per 100 000 population. Because GBD provides age-specific (rather than age-standardized) rates within individual five-year age brackets, the composite rate for youth aged 15–24 years (MR₁₅₋₂₄,) in calendar year t was computed as total deaths divided by total population across both brackets—mathematically equivalent to the population-weighted average of the two constituent age-specific rates [3]:

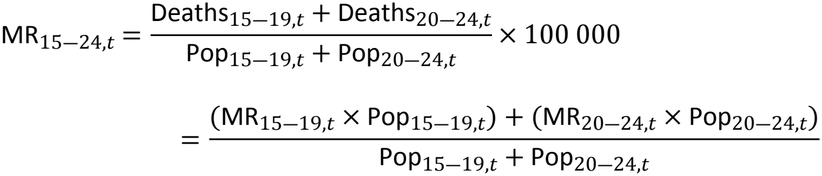

Prior to modeling, diagnostic assessment of the raw MR distributions revealed substantial positive skewness and heteroskedasticity across time. Discrete count-based distributions (e.g., Poisson or negative binomial regression) were methodologically rejected because the outcome was a continuous mortality rate rather than integer death counts. Consequently, a natural logarithmic transformation was applied to all rates:

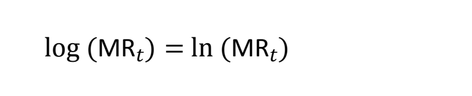

This transformation stabilized the error variance, normalized residual distributions, and permitted the parameterization of trends in terms of constant relative (percentage) annual changes [25]. In instances where specific cause-specific mortality rates were negligible or zero (e.g., specific mental disorders in select regions), values were handled without arbitrary imputation, and non-estimable parameters were designated as non-applicable.

### Statistical Modeling and Trend Analysis

To evaluate temporal trends, log-linear time-series ordinary least squares (OLS) regression models were fitted across each geographic region, income level, and cause category:

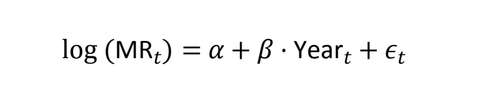

where α is the intercept, β represents the linear slope coefficient across calendar year (t = 1990, 1991, …, 2023), and ɛ represents the stochastic disturbance term.

To account for potential heteroskedasticity common in annual time series, all standard errors, test statistics, and 95% confidence intervals (CIs) were estimated using MacKinnon and White (HC3) heteroskedasticity-consistent robust covariance estimators [25]. To evaluate robustness against potential temporal autocorrelation across consecutive annual observations, sensitivity analyses were conducted using Newey–West heteroskedasticity and autocorrelation-consistent (HAC) standard errors (**S1 File**). Model goodness-of-fit was evaluated using the coefficient of determination (R²).

To facilitate epidemiological interpretation, the regression coefficient β was converted into the standard metric of Annual Percent Change (APC):

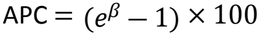

The corresponding 95% robust confidence intervals were derived from the lower and upper bounds of β (β_lower_ and β_upper_):

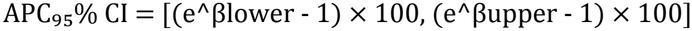

### Comparative Inferential Modeling (Pooled Interaction Models)

To formally test for statistical differences in temporal slopes across income strata and geographic benchmarks, rather than relying on overlapping confidence intervals, we specified multi-group pooled interaction models [3]:

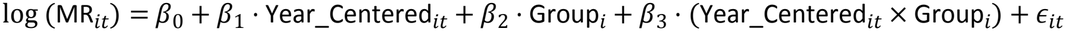

- Year_Centeredᵢ = Yearᵢ − 1990, centered at baseline to enhance intercept interpretability.
- Groupᵢ denotes categorical indicator variables for geographic regions or World Bank income categories.
- β_3_ represents the interaction term capturing the differential rate of change relative to the pre-specified reference category (High-Income Countries for income models; EMR or Global benchmarks for national comparative models).

All statistical tests were two-tailed, and significance was established at α = 0.05.

### Computational Pipeline and Software Environment

All data wrangling, algorithmic filtering, log-linear regressions, sensitivity checks, interaction models, and automated table generation were executed in Python (version 3.12) utilizing pandas (version 2.2.0), numpy (version 1.26.4), and statsmodels (version 0.14.1) (reproducible scripts are provided in **S3 File**). High-resolution, publication-quality visualizations were rendered using matplotlib (version 3.8.2) and seaborn (version 0.13.2) at 300 DPI in vector PDF and TIFF/PNG formats. Cross-validation of regression coefficients and robust standard error structures was performed in Stata/MP (version 17.0).

### Ethics Statement

This study was reviewed and approved by the Research Ethics Committee of the School of Public Health, Tehran University of Medical Sciences (TUMS), Tehran, Iran (Approval Code: IR.TUMS.SPH.REC.1404.197). Because the study was based exclusively on secondary analyses of publicly available, de-identified aggregate population-level data, the requirement for individual informed consent was waived by the ethics committee in accordance with national regulations and the Declaration of Helsinki.

## Results

### Global and Regional All-Cause Youth Mortality Trends (1990–2023)

Between 1990 and 2023, all-cause youth mortality (aged 15–24 years) declined significantly across global populations and within all six WHO geographic regions (Table 1). Globally, the age-specific youth mortality rate (MR) fell by 39.28% from 193.55 deaths per 100 000 population in 1990 to 117.51 per 100 000 in 2023 (absolute reduction: 76.03 per 100 000). Log-linear regression modeling demonstrated an Annual Percent Change (APC) of −1.82% (95% CI: −2.04% to −1.61%, p < 0.001), with a high coefficient of determination (R² = 0.9350), indicating a consistent, long-term linear reduction on the logarithmic scale (**Fig 1**).

**Fig 1.**
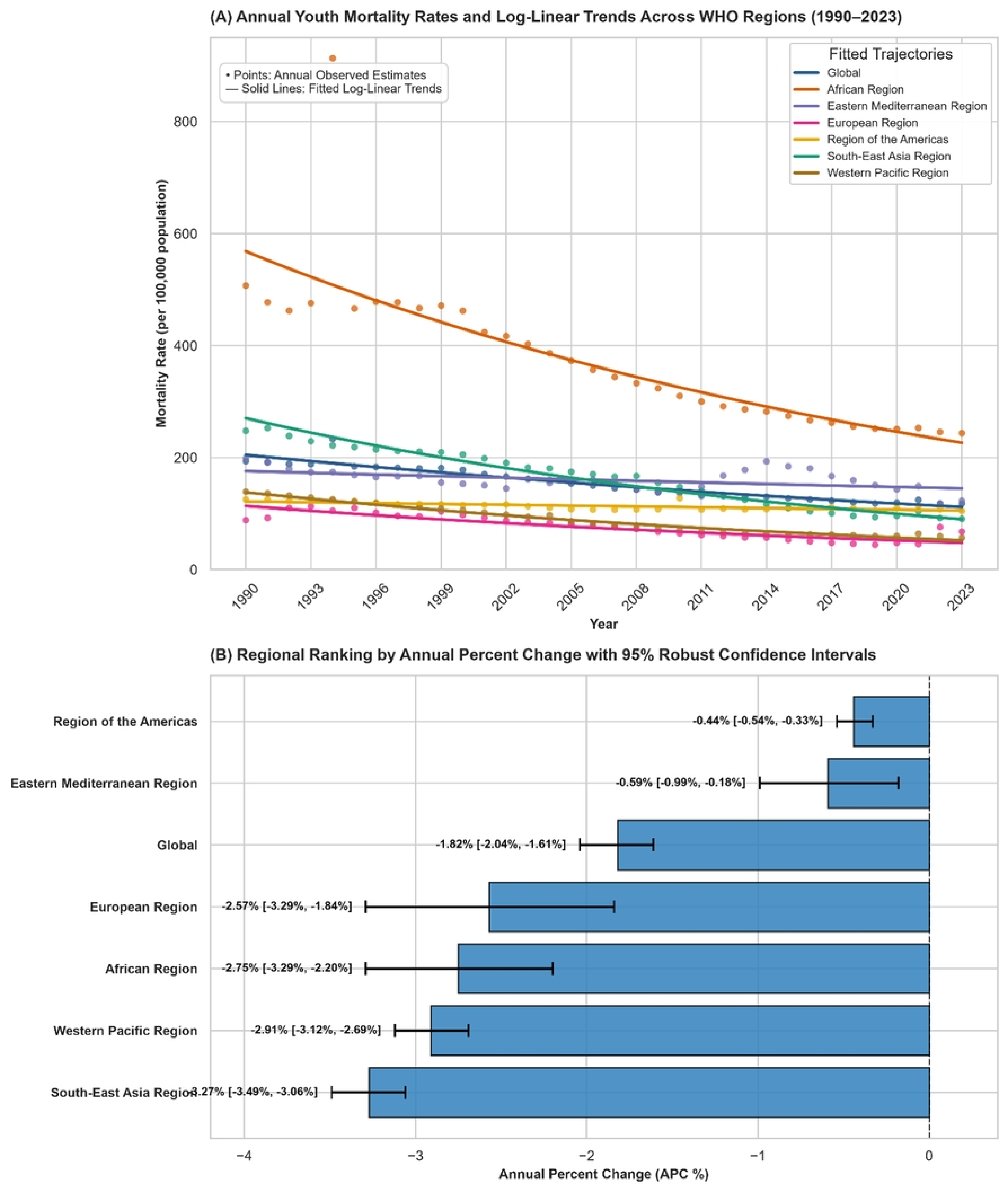
Global and regional trajectories of all-cause youth mortality, 1990–2023. (A) Annual time-series trends in age-specific youth mortality rate (MR per 100 000 population) across the six World Health Organization (WHO) geographic regions and the global benchmark. Data points represent annual estimates; lines depict log-linear trajectory fits. (B) Ranking of WHO regions by estimated Annual Percent Change (APC %). Horizontal bars denote point estimates; error bars indicate 95% robust confidence intervals.

**Table 1.** All-cause youth mortality and log-linear trends across WHO regions, 1990–2023.

| **Geographic Area** | **MR 1990\*** | **MR 2023\*** | **Absolute Change\*** | **Total Change (%)** | **Slope (β<sub>log</sub>)** | **Robust SE (HC3)** | **APC (%)** | **95% CI for APC** | **p-value** | **R<sup>2</sup>** |
|---|---|---|---|---|---|---|---|---|---|---|
| **Global** | 193.55 | 117.51 | -76.03 | -39.28 | -0.0184 | 0.0011 | -1.82 | -2.04 to -1.61 | <0.001 | 0.9350 |
| **South-East Asia (SEAR)** | 247.59 | 90.45 | -157.14 | -63.47 | -0.0333 | 0.0011 | -3.27 | -3.49 to -3.06 | <0.001 | 0.9653 |
| **Western Pacific (WPR)** | 138.86 | 56.58 | -82.28 | -59.26 | -0.0295 | 0.0010 | -2.91 | -3.12 to -2.69 | <0.001 | 0.9651 |
| **African Region (AFR)** | 507.16 | 243.69 | -263.48 | -51.95 | -0.0279 | 0.0025 | -2.75 | -3.29 to -2.20 | <0.001 | 0.8488 |
| **European Region (EUR)** | 88.22 | 67.52 | -20.70 | -23.46 | -0.0260 | 0.0036 | -2.57 | -3.29 to -1.84 | <0.001 | 0.7775 |
| **Eastern Mediterranean (EMR)** | 198.44 | 122.74 | -75.70 | -38.15 | -0.0059 | 0.0020 | -0.59 | -0.99 to -0.18 | 0.005 | 0.2437 |
| **Region of the Americas (AMR)** | 125.15 | 104.55 | -20.59 | -16.46 | -0.0044 | 0.0005 | -0.44 | -0.54 to -0.33 | <0.001 | 0.5721 |

\*MR (age-specific youth mortality rate) and Absolute Change are expressed as deaths per 100 000 population. β<sub>log</sub>: linear regression coefficient fitted on log-transformed MR; SE: heteroskedasticity-consistent robust standard error (HC3); APC: Annual Percent Change calculated as [exp(β<sub>log</sub>) − 1] × 100; CI: Confidence Interval; R<sup>2</sup>: coefficient of determination.

Cross-regional analysis revealed marked disparities in the pace of mortality transition (Table 1, **Fig 1**). The most rapid relative reductions were achieved in South-East Asia (APC = −3.27%, 95% CI: −3.49% to −3.06%, p < 0.001; R² = 0.9653), where MR dropped by 63.47% from 247.59 to 90.45 per 100 000, and the Western Pacific (APC = −2.91%, 95% CI: −3.12% to −2.69%, p < 0.001; R² = 0.9651; 59.26% decline). The African Region recorded the largest absolute mortality decline worldwide (reduction of 263.48 deaths per 100 000; APC = −2.75%, 95% CI: −3.29% to −2.20%, p < 0.001; R² = 0.8488), despite absorbing a severe mortality spike in 1994 attributable to the Rwandan genocide. The European Region also sustained a steady downward trajectory (APC = −2.57%, 95% CI: −3.29% to −1.84%, p < 0.001).

Conversely, progress was slower in two regions: the Region of the Americas recorded the slowest global decline (APC = −0.44%, 95% CI: −0.54% to −0.33%, p < 0.001; R² = 0.5721), dropping by only 16.46% over 34 years. The Eastern Mediterranean Region (EMR) exhibited sluggish progress (APC = −0.59%, 95% CI: −0.99% to −0.18%, p = 0.005) coupled with pronounced temporal volatility (R² = 0.2437), characterized by substantial mortality surges between 2011 and 2016 aligned with armed conflicts across the region. Sensitivity analyses using Newey–West HAC standard errors yielded consistent statistical inferences across the time series (**S1 File**).

### Global Cause-Specific Shifts and Etiological Triad

Decomposition of mortality trends by GBD Level 1 and Level 2 causes demonstrated divergent trajectories across disease categories (full cause-specific regression outputs are provided in **S2 File**):

#### Communicable, Maternal, Neonatal, and Nutritional (CMNN) Diseases

Globally, CMNN mortality contracted at the fastest rate among broad categories (APC = −2.48%, 95% CI: −2.74% to −2.21%, p < 0.001; R² = 0.9418), dropping by 51.31% from 65.99 to 32.13 per 100 000. This progress was spearheaded by substantial declines in enteric/diarrheal infections (APC = −3.80%, 95% CI: −3.96% to −3.63%, p < 0.001; R² = 0.9871), maternal and neonatal disorders (APC = −3.24%, 95% CI: −3.38% to −3.10%, p < 0.001; R² = 0.9904), and nutritional deficiencies (APC = −3.08%, p < 0.001). Regionally, South-East Asia recorded an 89.26% reduction in the youth mortality rate for maternal and neonatal disorders (APC = −7.21%, p < 0.001).

In contrast, global mortality from HIV/AIDS and sexually transmitted infections (STIs) remained stagnant over the full 34-year period (APC = +0.38%, 95% CI: −0.89% to +1.68%, p = 0.558; R² = 0.0202), characterized by an initial surge to a peak in 2002 followed by subsequent reductions. The Western Pacific Region experienced an escalating STI/HIV mortality trajectory, rising by 653.97% from 0.12 to 0.90 per 100 000 (APC = +6.48%, 95% CI: +5.11% to +7.87%, p < 0.001; R² = 0.8268).

#### Injuries and External Causes

All-cause injury mortality declined globally by 35.89% (APC = −1.67%, 95% CI: −2.04% to −1.31%, p < 0.001; R² = 0.8050). Unintentional injuries dropped by 49.65% (APC = −2.42%, p < 0.001), while transport injuries fell steadily by 36.49% from 29.46 to 18.71 per 100 000 (APC = −1.54%, 95% CI: −1.60% to −1.48%, p < 0.001; R² = 0.9919). Self-harm and interpersonal violence contracted globally by 25.45% (APC = −1.29%, p = 0.002).

However, external causes remained a concern in EMR, where self-harm and interpersonal violence expanded significantly (APC = +2.82%, 95% CI: +1.23% to +4.44%, p < 0.001; R² = 0.3533).

#### Non-Communicable Diseases (NCDs)

NCD mortality exhibited the slowest global decline (APC = −1.31%, 95% CI: −1.44% to −1.19%, p < 0.001; R² = 0.9323). Cardiovascular diseases (APC = −1.76%, p < 0.001), digestive diseases (APC = −1.84%, p < 0.001), and neoplasms (APC = −1.38%, p < 0.001) accounted for the majority of the global NCD reduction.

Crucially, the Region of the Americas diverged from global patterns, recording a statistically significant net increase in total youth NCD mortality (APC = +0.40%, 95% CI: +0.22% to +0.58%, p < 0.001; R² = 0.3659). This increase coincided with rising mortality from substance use disorders, which surged by 453.45% from 0.89 to 4.92 deaths per 100 000 (APC = +5.75%, 95% CI: +5.55% to +5.96%, p < 0.001; R² = 0.9896).

### Macroeconomic Gradients and The Transport Injury Paradox

Stratification by World Bank income groups demonstrated clear socioeconomic gradients in both baseline mortality and transition velocity (Table 2).

**Table 2.**
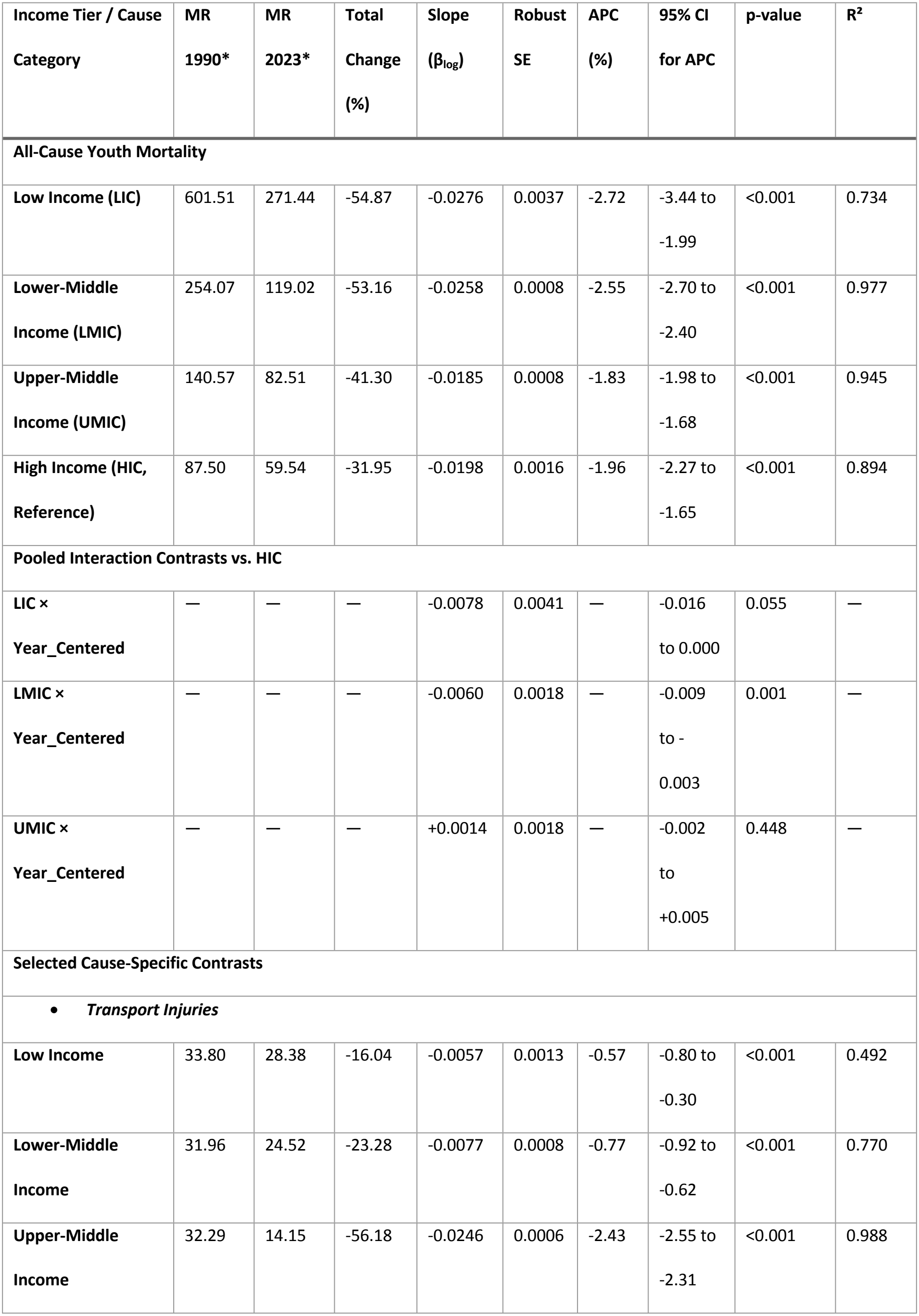
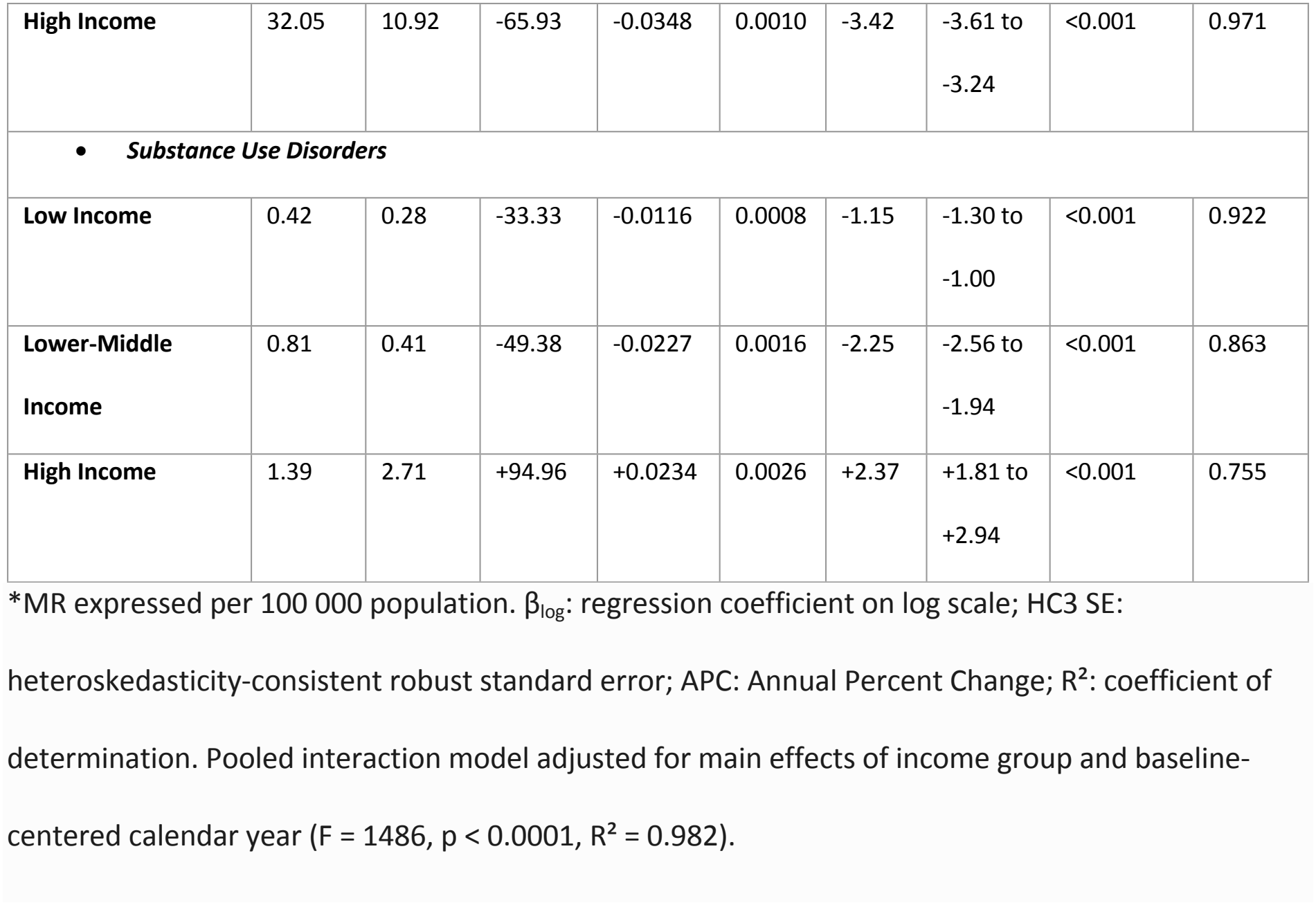
Youth mortality trends and cause-specific changes by World Bank income group, 1990–2023.

#### Overall Mortality Convergence

All four income strata recorded significant overall youth mortality reductions between 1990 and 2023 (p < 0.001). Absolute mortality was highest in low-income countries (LICs), where MR dropped by 54.87% from 601.51 to 271.44 per 100 000 (APC = −2.72%, 95% CI: −3.44% to −1.99%; R² = 0.734). Lower-middle-income countries (LMICs) exhibited the most uniform trajectory (R² = 0.977), falling by 53.16% (APC = −2.55%). In upper-middle-income countries (UMICs) and high-income countries (HICs), declines were more modest (APC = −1.83% and −1.96%, respectively).

In the pooled interaction model using HICs as the reference stratum (Table 2), the rate of mortality decline was significantly faster in LMICs than in HICs (β _interaction_ = −0.0060, z = −3.36, p = 0.001). In LICs, the interaction term indicated a steeper slope that did not reach statistical significance (β _interaction_ = −0.0078, z = −1.92, p = 0.055). Descriptively, the low- to high-income mortality rate ratio decreased from 6.87 to 4.56, and the absolute rate difference decreased from 514.01 to 211.90 per 100 000 between 1990 and 2023. For transport injuries, the corresponding rate ratio increased from 1.05 to 2.60.

#### The Transport Injury and Substance Use Disparity

Disaggregation of specific causes by income level unveiled a striking structural divergence (Table 2, **Fig 2**):

- **The Transport Injury Paradox:** HICs achieved the fastest relative reduction in transport injury mortality (APC = −3.42%, 95% CI: −3.61% to −3.24%, p < 0.001; R² = 0.971), followed by UMICs (APC = −2.43%). Conversely, LICs achieved only a negligible reduction in transport injury mortality rate (APC = −0.57%, 95% CI: −0.80% to −0.30%, p < 0.001; R² = 0.492), alongside LMICs (APC = −0.77%).
- **Substance Use Expansion in Affluent Economies:** In HICs, youth mortality attributable to substance use disorders increased significantly (APC = +2.37%, 95% CI: +1.81% to +2.94%, p < 0.001; R² = 0.755), contrasting with declines observed in LICs (APC = −1.15%) and LMICs (APC = −2.25%).

**Fig 2.**
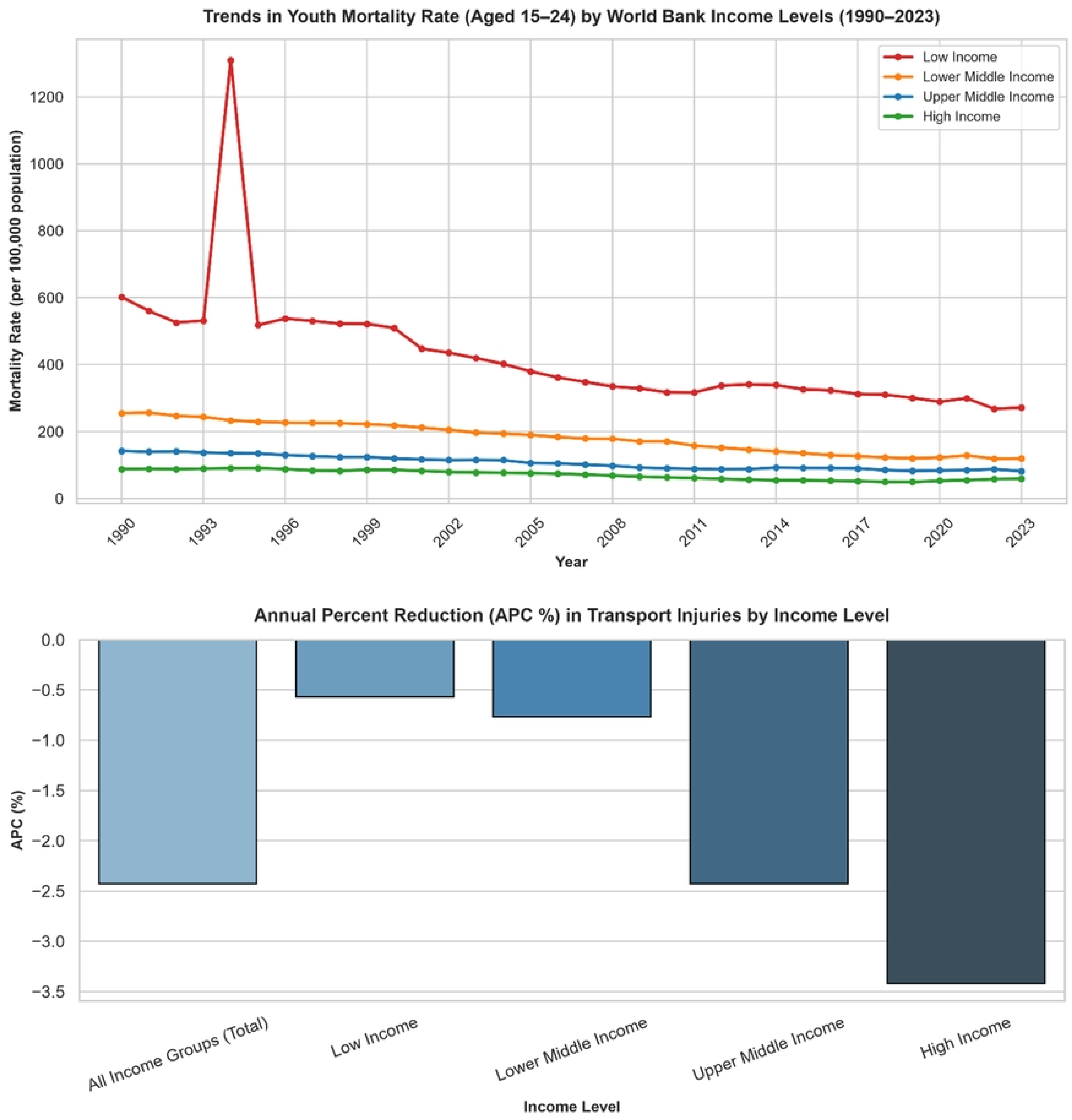
Macroeconomic disparities in youth mortality across World Bank income groups, 1990–2023. (A) 34-year temporal trajectories of all-cause youth MR (per 100 000 population) across World Bank income classifications. Shaded points indicate annual estimates; lines depict log-linear fits. (B) The Transport Injury Paradox: Annual Percent Change (APC %) in transport injury mortality across income tiers, highlighting rapid reductions in High-Income countries versus slower reductions in low- and lower-middle-income economies.

### National Trajectory and Benchmarking of the Islamic Republic of Iran

Analysis of the Iranian demographic profile revealed a substantial reduction in mortality (Table 3, **Fig 3**).

**Fig 3.**
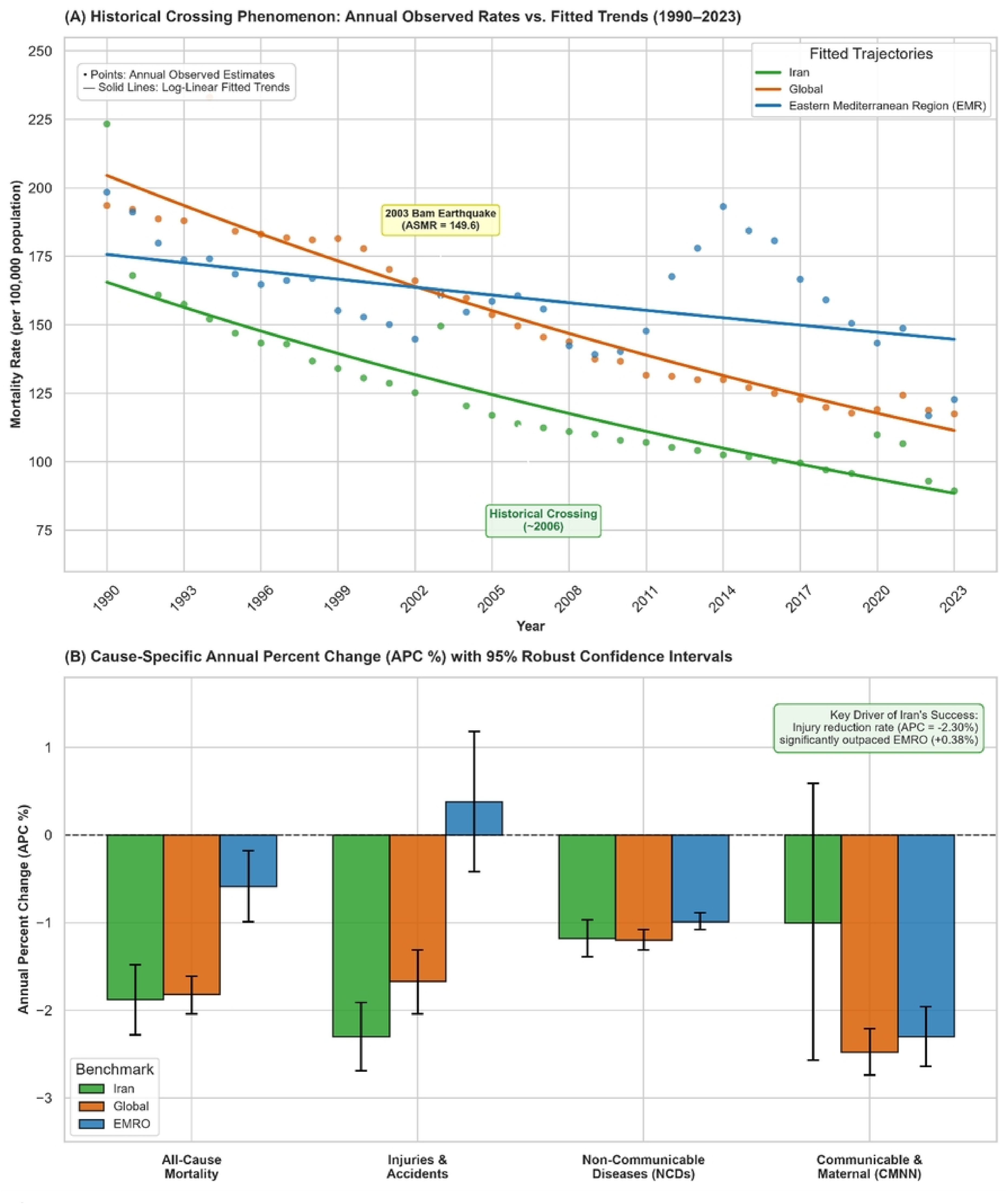
Youth mortality trajectories in Iran versus global and regional benchmarks, 1990–2023. (A) Annual time series of youth MR (per 100 000 population) comparing Iran with global and EMR benchmarks, transitioning from above both benchmarks in 1990 to below both in 2023. Peaks coincide with the 2003 Bam earthquake and the 2020 COVID-19 pandemic. (B) Cause-specific Annual Percent Change (APC %) comparing Iran against Global and EMR trajectories across Injuries, Non-Communicable Diseases (NCDs), and Communicable/Maternal (CMNN) diseases. Bars show point estimates; error bars indicate 95% robust confidence intervals.

**Table 3.** Youth mortality trends and interaction comparisons for Iran, global, and regional benchmarks, 1990–2023.

| **Region / Cause Category** | **MR 1990\*** | **MR 2023\*** | **Absolute Change\*** | **Total Change (%)** | **Slope (β<sub>log</sub>)** | **Robust SE** | **APC (%)** | **95% CI for APC** | **p-value** | **R²** |
|---|---|---|---|---|---|---|---|---|---|---|
| **All-Cause Youth Mortality** |  |  |  |  |  |  |  |  |  |  |
| **Iran** | 223.36 | 89.38 | -133.98 | -59.98 | -0.0190 | 0.0020 | -1.88 | -2.27 to -1.49 | <0.001 | 0.855 |
| **Global Benchmark** | 193.55 | 117.51 | -76.03 | -39.28 | -0.0184 | 0.0011 | -1.82 | -2.04 to -1.61 | <0.001 | 0.935 |
| **Eastern Mediterranean (EMR)** | 198.44 | 122.74 | -75.70 | -38.15 | -0.0059 | 0.0021 | -0.59 | -0.99 to -0.18 | 0.005 | 0.244 |
| **Pooled Interaction Models** |  |  |  |  |  |  |  |  |  |  |
| ***Ref: EMR (Regional)*** |  |  |  |  |  |  |  |  |  |  |
| **Iran Main Effect** | — | — | — | — | -0.0595 | 0.0500 | — | -0.157 to 0.038 | 0.234 | — |
| **Year_Centered × Iran** | — | — | — | — | -0.0131 | 0.0029 | — | -0.019 to -0.007 | <0.0001 | — |
| ***Ref: Global (Worldwide)*** |  |  |  |  |  |  |  |  |  |  |
| **Iran Main Effect** | — | — | — | — | -0.2115 | 0.0478 | — | -0.305 to -0.118 | <0.001 | — |
| **Year_Centered × Iran** | — | — | — | — | -0.0006 | 0.0023 | — | -0.005 to 0.004 | 0.808 | — |
| **Cause-Specific Shifts in Iran** |  |  |  |  |  |  |  |  |  |  |
| **Injuries and Accidents** | 165.37 | 54.10 | -111.26 | -67.28 | -0.0233 | 0.0021 | -2.31 | -2.71 to -1.91 | <0.001 | 0.891 |

#### Comparison of mortality trends

In 1990, youth mortality in Iran stood at 223.36 deaths per 100 000 population, substantially exceeding both the global benchmark (193.55 per 100 000) and the EMR regional average (198.44 per 100 000). Over the 34-year study period, Iran achieved a 59.98% overall mortality reduction, reaching 89.38 deaths per 100 000 in 2023 (absolute reduction: 133.98 per 100 000; Table 3).

The pace of mortality decline in Iran (APC = −1.88%, 95% CI: −2.27% to −1.49%, p < 0.001; R² = 0.855) was more than three times faster than the EMR regional average (APC = −0.59%, p = 0.005) and was similar to the global rate of decline (APC = −1.82%). In Newey–West HAC sensitivity analyses, these slopes remained statistically significant for Iran (HAC SE = 0.0021, p < 0.001), Global (HAC SE = 0.0011, p < 0.001), and EMR (HAC SE = 0.0027, p = 0.029) (**S1 File**). Consequently, Iran’s trajectory intersected the regional average around 1992 and crossed below the global average around 2006, concluding the observation period 27.2% below EMR and 23.9% below global mortality levels (**Fig 3A**).

In the pooled interaction model (Table 3), the interaction term testing Iran’s slope relative to EMR indicated a difference in estimated slopes:

β_interaction_ = −0.0131 (z = −4.50, p < 0.0001)

confirming that Iran’s accelerated survival gains were statistically distinct from the slower regional decline. Iran’s slope did not differ significantly from the global average (β _interaction_ = −0.0006, p = 0.808).

#### Changes in injury-related mortality

Cause-specific analysis indicated a substantial reduction in injury-related mortality in Iran (Table 3, **Fig 3B**):

- **Injuries:** Fatal injuries fell by 67.28% from 165.37 to 54.10 per 100 000 (APC = −2.31%, 95% CI: −2.71% to −1.91%, p < 0.001; R² = 0.891). Within the transport/road injury subcategory, mortality declined from 87.44 to 29.90 per 100 000 (APC = −2.57%, p < 0.001). In contrast, injury mortality across EMR stagnated with a non-significant positive slope (APC = +0.38%, p = 0.351).
- **NCDs:** Non-communicable diseases fell by 36.01% from 47.12 to 30.15 per 100 000 (APC = −1.19%, p < 0.001; R² = 0.849), consistent with international trends.
- **CMNN Diseases:** Communicable and maternal deaths declined from 10.87 to 5.13 per 100 000. However, the log-linear slope did not reach statistical significance (APC = −1.01%, p = 0.214; R² = 0.086), which may partly reflect the relatively low baseline rate. In 2023, the three broad Level 1 cause categories summed exactly to Iran’s all-cause mortality rate (54.10 + 30.15 + 5.13 = 89.38 per 100 000).

#### Epidemiological Shocks Captured in Time-Series

Iran’s annual trajectory captured two major exogenous shocks (**Fig 3A**): (1) a sharp spike in 2003 (MR rising to ∼150 per 100 000) coinciding with the devastating Bam earthquake (December 2003); and (2) a secondary transient elevation in 2020 coinciding with the onset of the COVID-19 pandemic, followed by rapid recovery to historic lows by 2023.

## Discussion

### Principal Findings

This 34-year longitudinal ecological study provides a comprehensive global, regional, and income-stratified assessment of youth mortality (aged 15–24 years) and its underlying causes between 1990 and 2023, while benchmarking the long-term transition of the Islamic Republic of Iran. Our findings demonstrate an overall 39.28% reduction in global youth mortality (APC = −1.82%). However, this progress has been characterized by substantial geographic divergence and macroeconomic inequities.

While South-East Asia and the Western Pacific recorded rapid declines exceeding 59%, the Americas and the Eastern Mediterranean exhibited slower declines. Cause-specific decomposition unveiled a dual transition: traditional infectious and maternal causes contracted substantially, yet transport injuries declined slowly in developing economies, and mortality from substance use disorders escalated dramatically in the Americas (APC = +5.75%). Across economic strata, a persistent “transport injury paradox” emerged, wherein high-income countries achieved rapid transport safety gains while low-income settings experienced slower reductions in transport injury mortality.

Crucially, Iran achieved a substantial 59.98% mortality reduction (APC = −1.88%), moving from above global and regional averages in 1990 to below both by 2023—a trajectory statistically confirmed via interaction modeling (β _interaction_ = −0.0131, p < 0.0001) to have significantly outpaced the broader Eastern Mediterranean Region (EMR).

### The Lagging Pace of Youth Mortality Decline and Regional Heterogeneity

Our finding that global youth mortality declined by 39.28% over three decades aligns with prior global evaluations demonstrating that youth survival has lagged substantially behind the 59% reduction achieved in children under 5 years [3, 8], with mortality among older children and youth proving more resistant to conventional public health frameworks [4].

This structural disparity stems from fundamental etiological differences: childhood survival agendas under the MDGs successfully targeted biological vulnerabilities through cost-effective clinical and community interventions (e.g., universal immunization, oral rehydration salts, and nutritional supplementation) [3, 12]. Conversely, youth mortality is predominantly driven by external injuries, structural violence, psychiatric distress, and behavioral risk factors [5, 11]. Mitigating these hazards demands complex, inter-sectoral policies—including judicial reforms, transport infrastructure engineering, vehicle safety regulations, and alcohol and illicit drug control—that extend beyond the purview of healthcare ministries alone [26, 27]. Consequently, young people have remained a neglected demographic in global health financing, creating an enduring “missing middle” between early childhood programs and adult chronic disease initiatives [1].

Geographically, the slower declines observed in the Region of the Americas (APC = −0.44%) and EMR (APC = −0.59%) coincided with differing regional circumstances. In the Americas, slower overall declines coincided with documented epidemics of synthetic opioid (fentanyl) and psychostimulant overdoses in North America [22, 23], alongside persistent firearm-related homicides and interpersonal violence in parts of Central and South America [16, 30]. In EMR, as documented by Mokdad and colleagues (2018), chronic sociopolitical instability and protracted armed conflicts across Syria, Iraq, Yemen, Afghanistan, and Libya have elevated collective violence as a leading contributor to youth DALYs while disrupting trauma networks and civilian health infrastructure [3, 32, 33], partly explaining the poor linear model fit (R² = 0.244) and pronounced temporal volatility observed in EMR [35].

### Income-related differences in transport injury mortality

Our findings elucidate a substantial difference across World Bank income strata, particularly regarding road transport injuries. While high-income countries achieved an Annual Percent Change of −3.42% in transport injury mortality, low-income countries registered an APC of only −0.57%, despite implementing national road safety declarations. This empirical divergence supports the transport injury paradox identified by Peden and colleagues (2022) and Khan and colleagues (2021) [14, 15]: in low- and lower-middle-income economies, rapid economic expansion and urbanization have spurred explosive motorization, predominantly via motorized two- and three-wheelers, far outpacing the development of road infrastructure, pedestrian walkways, speed enforcement, and pre-hospital trauma care systems [15].

Consequently, vulnerable road users—primarily young pedestrians and motorcyclists—bear an overwhelming burden of fatal trauma in LMICs, whereas in HICs, fatal casualties are primarily vehicle occupants protected by crashworthiness standards, mandatory seatbelts, and advanced trauma centers [14, 29]. These macroeconomic disparities are consistent with the hypothesis that economic growth in developing countries, when decoupled from equitable infrastructure investments and strict enforcement of traffic safety legislation, inadvertently accelerates youth exposure to fatal road hazards [28, 31].

### Emerging Behavioral and Psychiatric Threats in Youth Health

A critical finding of this study is the rapid emergence of non-communicable behavioral causes of death that challenge traditional notions of adolescent resilience. The 453.45% surge in substance use disorder mortality in the Americas (APC = +5.75%) and +94.96% rise in HICs (APC = +2.37%) represents a major public health concern [21, 22]. The proliferation of highly potent synthetic opioids and multi-substance contamination has escalated fatal overdoses into a primary driver of youth premature mortality, mirroring patterns of “deaths of despair” previously documented in older working-age cohorts [24, 25].

Parallel concerns surround youth mental health and self-harm. While global mortality from the composite GBD category of self-harm and interpersonal violence exhibited a modest decline (APC = −1.29%), independent analyses by Yan and colleagues (2024) and others indicate that youth suicide trajectories have stagnated or reversed in several high-income settings, potentially associated with academic competitiveness, economic precarity, cyberbullying, and digital social isolation [13, 19, 20]. Furthermore, as documented across European cohorts, YLLs from psychiatric disorders have expanded significantly, highlighting the potential value of integrating adolescent-friendly mental health screening and community-based suicide prevention into mainstream health systems [17, 18].

### Potential contributors to mortality reduction in Iran

The epidemiological trajectory of the Islamic Republic of Iran shows a substantial reduction in youth mortality within a volatile geopolitical region [36]. In 1990, Iran’s youth mortality rate (223.36 per 100 000) was markedly elevated, reflecting the aftermath of the eight-year Iran-Iraq war and high post-war injury rates [36]. By 2023, Iran’s rate fell to 89.38 per 100 000, achieving a 59.98% overall reduction that crossed below both regional and global benchmarks. Our pooled interaction model statistically verified that Iran’s slope outpaced the broader EMR region (β _interaction_ = −0.0131, p < 0.0001).

This transition was driven overwhelmingly by a 67.28% reduction in injury-related deaths (APC = −2.31%) and a 65.8% drop in transport injury mortality (APC = −2.57%) [36]. In the early 2000s, road injuries in Iran constituted a severe national emergency, with traffic mortality exceeding 30 per 100 000 [37, 38]. The subsequent decline may be partly associated with national interventions implemented over the past two decades [38, 39]:

1. **Legislative Reform and Traffic Enforcement:** The enactment of the Comprehensive Traffic Penalties Law in 2011, strict enforcement of mandatory seatbelt usage for all vehicle occupants, and compulsory helmet laws for motorcyclists [38].
2. **Automated Surveillance and Infrastructure:** Nationwide deployment of automated intelligent speed-enforcement cameras across intercity corridors and systematic elimination of high-risk roadway “blackspots” [39].
3. **Pre-Hospital Emergency Care Expansion:** Rapid expansion of the national emergency medical services network (EMS-115), establishment of roadside trauma stations, and deployment of air ambulance services, which may have improved timely access to trauma care [36, 37].
4. **Resilient Primary Health Care Base:** Iran’s established network of rural health houses (Behvarz) and urban health posts ensured that communicable and maternal causes remained at an epidemiological “floor” throughout the study period (p = 0.214), allowing national health resources to concentrate effectively on injury and NCD mitigation [36].

However, given the ecological design of this analysis, the independent causal effects of individual national policies cannot be isolated from concurrent socioeconomic and demographic changes. Despite these reductions, transport injuries remain the leading cause of death among Iranian youth, with motorized two-wheelers contributing disproportionately to young male fatalities [38, 40]. Furthermore, rising substance misuse and youth self-harm attempts linked to macroeconomic stressors warrant disaggregated surveillance and evaluation of community mental health interventions [41–43].

### Strengths and Limitations

This study possesses several major strengths:

- **Longitudinal Depth:** It encompasses 34 consecutive years of standardized data (1990–2023), avoiding the artifacts of short-term or cross-sectional comparisons [44].
- **Methodological Rigor:** By utilizing natural log-transformed mortality rates (log(MR)), HC3 robust standard errors, and Newey–West HAC sensitivity analyses to address skewness, heteroskedasticity, and temporal autocorrelation [25].
- **Inferential Interaction Modeling:** Rather than relying on descriptive overlap of confidence intervals, pooled interaction models were formally implemented to test slope convergence/divergence across income strata and between Iran, EMR, and global benchmarks [3].

Several limitations must be acknowledged:

- **Ecological Fallacy and Non-Causal Inference:** As an ecological time-series analysis based on aggregated country- and regional-level data, the observed population-level associations cannot be directly extrapolated to individual-level causal inference [27].
- **GBD Modeling and Registration Uncertainty:** Although GBD applies sophisticated correction algorithms for incomplete registration and misclassified “garbage codes,” primary vital registration quality varies substantially between high-income economies and low-income settings (where verbal autopsy and geospatial modeling predominate), introducing wider uncertainty intervals in sub-Saharan Africa and conflict-affected EMR nations [27, 44].
- **Time-Series Specification and Classification Constraints:** Although HC3 standard errors do not account for serial correlation, Newey–West HAC sensitivity analyses confirmed that our main inferences remained robust to temporal autocorrelation (**S1 File**). Nevertheless, fitting a single log-linear slope across 34 years may obscure non-linear inflection points (particularly in EMR). Additionally, macro-level data precluded adjustment for individual-level confounders [25]; using static GBD World Bank income-group classifications does not capture transitions of countries across income tiers over time; overlapping populations exist in Iran and benchmark comparisons; and minor differences between global cause-specific breakdowns across extraction tables and all-cause rates in 2023 reflect separate GBD pandemic-related categories and rounding.

### Policy Implications

Because this ecological time-series analysis is descriptive and cannot establish the causal effectiveness of specific interventions, its findings should be used to prioritize high-burden populations and adverse mortality trajectories rather than to issue prescriptive policy mandates. Sequenced according to the magnitude of residual mortality and divergent trends observed in our data, several priority areas warrant consideration:

- **Global and Regional Priorities (LICs, AFR, EMR, and WPR):** Reducing persistent survival inequalities requires prioritizing settings with the highest absolute youth mortality and slowest progress. In 2023, all-cause youth mortality remained highest in low-income countries (271.44 per 100 000) and the African Region (243.69 per 100 000), while transport injury declines in LICs (APC −0.57%) and LMICs (APC −0.77%) lagged markedly behind high-income countries (APC −3.42%). Strengthening road safety and post-crash trauma capacity therefore represents a primary priority in lower-income settings. Independent systematic reviews and evidence-gap maps indicate that legislative measures—particularly speed enforcement and mandatory helmet laws—yield the strongest reductions in road fatalities when coupled with consistent enforcement, alongside context-appropriate pre-hospital trauma care and speed-conscious road engineering [14, 15, 49–51]. In EMR, where overall decline was sluggish (APC −0.59%), injury mortality stagnated (APC +0.38%), and self-harm and interpersonal violence increased (APC +2.82%), protecting civilian youth and preserving trauma and health-service continuity remain critical; where suicide and self-harm prevention strategies are considered, multilevel community, educational, and primary healthcare approaches supported by independent meta-analytic evidence warrant context-specific adaptation [33, 52, 53]. In the Western Pacific, despite rapid overall reductions (APC −2.91%), the sharp relative rise in HIV/AIDS and STI mortality (APC +6.48%) underscores the importance of evaluating youth-accessible sexual health services and integrated biomedical, behavioral, and structural prevention packages shown in systematic reviews to improve HIV/STI testing and reduce risk behaviors [54, 55].
- **High-Income Settings and the Region of the Americas:** In the Americas (overall APC −0.44%) and HICs, adverse trajectories are increasingly driven by substance use disorder mortality (APC +5.75% in AMR; +2.37% in HICs). Reversing these trends requires evaluating and scaling harm-reduction and treatment strategies supported by independent effectiveness evidence. Specifically, a recent systematic review and meta-analysis demonstrates that community-based overdose education and naloxone distribution substantially reduce opioid overdose fatalities [56], while outpatient and youth-focused reviews support medications for opioid use disorder (such as buprenorphine and methadone) and comprehensive harm-reduction services as effective in lowering overdose and all-cause mortality among adolescents and young adults [57, 58].
- **Prioritized Considerations for the Islamic Republic of Iran:** Aligned strictly with Iran’s 2023 cause-specific mortality profile (overall MR: 89.38 per 100 000), national priorities should be sequenced as follows:
- Sustaining and deepening injury and road traffic reductions (First Priority): Although fatal injuries declined by 67.28% since 1990, injuries (54.10 per 100 000) and road traffic crashes (29.90 per 100 000) still account for the largest share of remaining youth deaths in Iran. Maintaining road safety gains therefore remains the highest-leverage priority. Any targeted enhancements—such as sustained enforcement of helmet and speed-control legislation or optimization of pre-hospital trauma networks—should draw on independent LMIC systematic reviews and national evaluations confirming their effectiveness [38, 39, 49, 50].
- Addressing the growing relative share of non-communicable diseases (Second Priority): With communicable and maternal mortality remaining low (5.13 per 100 000) and injuries declining more rapidly, NCDs (30.15 per 100 000; APC −1.19%) now represent roughly one-third of Iran’s youth mortality, highlighting the need to sustain youth-oriented NCD prevention within the existing primary health care (PHC) infrastructure.
- Strengthening disaggregated surveillance before scaling behavioral interventions (Exploratory Priority): Because this ecological analysis did not separately model subnational or cause-specific trends for youth self-harm or substance use disorders in Iran, national authorities should first strengthen cause-specific youth surveillance—contextualized by regional/HIC divergences and domestic studies [40–43]—to determine where targeted interventions are warranted. Should expanded PHC mental health screening or suicide prevention be pursued, program design should rely on independent effectiveness evidence from multilevel and PHC-integrated suicide prevention studies, including systematic reviews and regional Iranian PHC evaluations [52, 53, 59, 60].

## Conclusions

Over the past 34 years, global youth mortality (aged 15–24 years) declined by 39.28% (APC = −1.82%). However, progress varied across geographic and economic groups. While communicable and maternal causes have receded, the global burden of youth mortality is increasingly dominated by lagging transport safety reductions in developing countries and escalating substance misuse and mental health crises in affluent nations.

The Islamic Republic of Iran recorded a 59.98% mortality reduction, moving from above to below regional and global rates, largely coinciding with substantial reductions in fatal injuries. To reduce preventable youth mortality, global and national health systems may consider multi-sectoral strategies that address the structural and behavioral determinants of youth survival.

## Data Availability

No new data were generated by this study. The data underlying the findings are publicly available from the Global Burden of Disease Study 2023 Results Tool (https://vizhub.healthdata.org/gbd-results/), the United Nations World Population Prospects 2022 Revision (https://population.un.org/wpp/), and World Bank Open Data (https://data.worldbank.org/). The extraction parameters are provided in S2 File and the reproducible analysis code is provided in S3 File. No restricted or individual-level data were used.

https://population.un.org/wpp/

https://vizhub.healthdata.org/gbd-results/

## Acknowledgments

The authors acknowledge the Institute for Health Metrics and Evaluation (IHME) for making the Global Burden of Disease 2023 estimates publicly accessible, and Tehran University of Medical Sciences for institutional support.

## Supporting information

**S1 File. Complete log-linear regression results and Newey–West HAC sensitivity analyses.** Full HC3 log-linear OLS regression tables, pooled interaction model outputs, and Newey–West heteroskedasticity and autocorrelation-consistent (HAC) sensitivity comparisons across WHO regions, World Bank income groups, and Iran.

**S2 File. GBD 2023 extraction specifications and full cause-specific regression results.** Compiled GBD 2023 extraction parameters, World Bank income classifications, and cause-specific APC estimates for all Level 1–3 causes across global and regional strata (1990–2023).

**S3 File. Reproducible Python analytical code.** Documented Python scripts (pandas, statsmodels, matplotlib, seaborn) used for data pre-processing, log-linear trend modeling (HC3 and Newey–West HAC), pooled interaction contrasts, and figure generation.

